# Development of a proposed day-surgery pathway framework for benign breast masses incorporating internet-enabled physician–nurse collaboration: a Delphi study

**DOI:** 10.64898/2026.12.04.26369713

**Authors:** Shanshan Lei, Yingyao Xiao, Liyan Jiang, Fang Xiong, Dong Jiang, Hui Li

## Abstract

Objective: To develop a standardized day-surgery pathway for benign breast masses based on an Internet-based integrated medical–nursing care model. Methods: A preliminary item pool was generated through a literature review, a cross-sectional survey, and semi-structured interviews. The cross-sectional survey included 164 patients undergoing day surgery for benign breast masses and was used to identify factors associated with preoperative anxiety. Semi-structured interviews were conducted with patients, breast surgeons and nurses, and internet-hospital platform personnel to refine pathway content. Two rounds of Delphi consultation were then completed with 21 experts from tertiary hospitals and nursing institutions. Excel 2016 and SPSS 27.0 were used to calculate the expert response rate, authority coefficient, coefficient of variation, and Kendall’s coefficient of concordance (W). Results: The preliminary quantitative phase identified seven factors associated with preoperative anxiety in the fitted regression model: previous surgery, chronic disease history, knowledge of the day-surgery process, knowledge of anesthesia methods, knowledge of preoperative physical preparation, knowledge of postoperative pain management, and knowledge of wound care. Qualitative interviews yielded four themes: information support, medical–nursing collaboration, postoperative self-management, and platform usability. In the Delphi phase, the response rate was 100% in both rounds, and the expert authority coefficient was 0.836. The mean importance scores for third-level indicators were 4.746 in round 1 and 4.791 in round 2; the range of coefficients of variation narrowed from 0.000–0.194 to 0.000–0.169. In round 2, Kendall’s W values for the first-, second-, and third-level indicators were 0.333, 0.140, and 0.263, respectively (all P<0.001). The final pathway comprised 5 first-level indicators, 24 second-level indicators, and 100 third-level indicators. Conclusion: The study produced a proposed framework informed by literature, patient and stakeholder input, and expert importance ratings. Its feasibility, acceptability, and clinical effectiveness require prospective implementation and intervention evaluation.

---

Benign breast conditions are commonly encountered in breast outpatient practice ^[1]^. For selected patients with benign breast lesions requiring removal, excision can be performed in an outpatient or day-surgery setting, depending on lesion characteristics and the procedure used ^[2,3]^.Day-surgery management can shorten hospital stays and reduce direct medical costs for selected patients with benign breast lesions ^[2,4]^. However, recovery after discharge places demands on patients and their families, highlighting the need for clear information about expected recovery and procedure-specific self-care ^[5]^. Day-surgery guidelines recommend providing patients and carers with information before admission about attendance arrangements, planned procedures, anaesthesia, and postoperative care, together with written discharge instructions on warning signs and when to seek help ^[6]^. Digital interventions have been investigated as a means of extending perioperative support beyond hospital encounters, including improved understanding of surgical information following multimedia-assisted education ^[8]^, reduced early postoperative anxiety and distress with an informative mobile application ^[7]^. In ambulatory breast reconstruction, mobile app–based monitoring reduced in-person follow-up visits and improved patient-reported convenience ^[9]^, while a WeChat-based nursing intervention improved health-related quality of life following breast cancer surgery ^[10]^. Digital preoperative education has also been examined among patients with benign breast nodules ^[11]^. Alongside these patient-facing interventions, a WeChat-based day-surgery protocol specified complementary responsibilities for nurses, surgeons, anaesthesiologists, and psychological support staff ^[12]^, and a randomized trial in orthopedic surgery found that team-based digital communication reduced patient-initiated telephone calls and improved satisfaction with access to care ^[13]^. These findings establish a basis for digitally supported perioperative care, but they do not establish the effectiveness of a coordinated pathway for benign breast day surgery. Moreover, a randomized trial of app-supported day-surgery follow-up found no improvement in patient-reported recovery, indicating that adding a digital communication channel alone does not ensure better outcomes ^[14]^. For benign breast day surgery, the design task is therefore to specify how condition-relevant care components— including preoperative preparation, education, communication of pathology results, and home-recovery support—can be organized across perioperative stages and linked to physician and nursing responsibilities. Research on professional experiences of digital communication further highlights the need to consider cross-setting information exchange and workflow demands ^[15]^. Accordingly, this study aimed to develop a proposed internet-enabled physician–nurse collaborative care pathway for patients undergoing day surgery for benign breast masses, drawing on literature, patient survey findings, stakeholder interviews, and Delphi assessment of item importance. The study provides a foundation for subsequent operational refinement and evaluation of implementation feasibility and patient outcomes.

## 1. Methods

### 1.1 Research team: A multidisciplinary research team was established to develop the pathway

The team comprised one associate chief physician in breast surgery, two head nurses, and two graduate students. The associate chief physician and head nurses were responsible for overall study design, methodological supervision, and expert recruitment, whereas the graduate students were responsible for literature review, item development, questionnaire preparation, and data management.

### 1.2 Preliminary development of the pathway

#### 1.2.1 Literature review and cross-sectional survey

Relevant literature on perioperative management in breast day surgery, patient anxiety, health knowledge, internet-based medical services, and medical–nursing collaboration was reviewed to define the conceptual scope of the pathway. In addition, a cross-sectional survey was conducted from 1 December 2024 to 1 January 2025 among 164 patients undergoing day surgery for benign breast masses at Hunan Provincial People’s Hospital (This study was performed in accordance with the ethical principles of the Declaration of Helsinki. This study was approved by the Medical Ethics Committee of Hunan Provincial People’s Hospital (Approval No. 2024-96.1). Written informed consent was obtained from all individual participants included in the study prior to data collection.). Health knowledge was assessed using a 19-item day-surgery health knowledge questionnaire, and anxiety was assessed using the Self-Rating Anxiety Scale. Multiple linear regression identified seven independent factors associated with preoperative anxiety, and these findings were used to prioritize pathway content related to perioperative information, anesthesia education, physical preparation, wound care, and postoperative pain management.

#### 1.2.2 Semi-structured interviews

Purposive sampling was used to recruit patients with moderate-to-high preoperative anxiety, breast surgeons and nurses from tertiary hospitals, and internet-hospital platform managers or operators. Interviews were continued until thematic saturation was reached. Thematic analysis identified four key themes—information support, medical–nursing collaboration, postoperative self-management, and platform usability—which were used to refine the preliminary item pool. Based on these findings, items such as planned surgery date information, cultivation of self-management ability, and readmission-related evaluation were added to the draft pathway(see Supplementary File 1 for full version).

The pathway framework drew on a literature review, patient survey findings, stakeholder interviews, and expert consultation. The timing and contribution of each source to specific item-pool versions require explicit reporting.

### 1.3 Delphi consultation

#### 1.3.1 Selection of experts

Experts with substantial experience in breast surgery or nursing management were invited to participate. Inclusion criteria were as follows: (1) physicians with at least an attending-level title or nurses with at least a nurse practitioner–level title; (2) bachelor’s degree or above; (3) at least 5 years of experience in breast-mass surgery or minimally invasive vacuum-assisted excision, with familiarity with perioperative management^[20]^; and (4) willingness to complete two rounds of consultation. Based on the scope of the study and practical feasibility, 21 experts were invited.

#### 1.3.2 Questionnaire design

The Delphi questionnaire included an introduction to the study, instructions for completion, an expert information form, a familiarity and judgment-basis form, and the pathway indicator-rating form. Indicator importance was rated on a 5-point Likert scale from 1 (very unimportant) to 5 (very important)^[21]^. After round 1, indicators with a mean score >3.5 and a coefficient of variation (CV) ≤0.25 were retained, revised, or merged according to expert comments before being submitted for round 2.

#### 1.3.3 Delphi procedure

1. Mode of consultation: After discussion within the research team and consultation with peers, electronic correspondence was selected as the consultation method.
2. Consultation period: The two Delphi rounds were conducted from February to March 2025. Each round lasted 2 weeks, including questionnaire completion and collation of responses.
3. Consultation process: Experts were informed in advance about the study and questionnaire schedule. Questionnaires were distributed uniformly, and reminders were provided to ensure timely completion. After round 1, the research team summarized comments, revised items, and prepared the round-2 questionnaire together with feedback on the previous round. The process ended after round 2 because expert opinions had become sufficiently stable and convergent.

### 1.4 Statistical analysis

Data were entered using Excel 2016 and analyzed using SPSS 27.0. In the preliminary quantitative phase, appropriate descriptive and inferential analyses were used, and multiple linear regression was performed to identify factors associated with preoperative anxiety. In the Delphi phase, expert engagement was described by the response rate. Expert authority was evaluated using the authority coefficient Cr=(Ca+Cs)/2^[22–23]^, where Ca represents judgment basis and Cs represents familiarity with the consultation content. Opinion concentration was assessed using the mean score, full-score rate, and CV, and coordination of expert ratings was assessed using Kendall’s coefficient of concordance (W). A two-sided P value <0.05 was considered statistically significant.

## 2. Results

### 2.1 Preliminary findings used for item generation

In the preliminary quantitative phase, the median total health-knowledge score of the 164 patients was 26 (IQR 25-28). Multiple linear regression identified seven factors associated with preoperative anxiety in the fitted regression model: previous surgery, chronic disease history, knowledge of the day-surgery process, knowledge of anesthesia methods, knowledge of preoperative physical preparation, knowledge of postoperative pain management, and knowledge of wound care. Semi-structured interviews further identified four themes— information support, medical–nursing collaboration, postoperative self-management, and platform usability—which were used to refine the preliminary pathway framework.

### 2.2 Characteristics of experts

Twenty-one experts from four tertiary hospitals in three provinces or municipalities in China and two higher nursing institutions participated in the Delphi consultation. Their detailed characteristics are shown in Table 1.

**Table 1.** Characteristics of Delphi experts (n = 21).

| **Characteristic** | **Category** | **n** | **%** |
|---|---|---|---|
| Age, years | 30-39 | 5 | 23.8 |
|  | 40-49 | 12 | 57.1 |
|  | 50-59 | 4 | 19.1 |
| Years of work experience | <10 | 9 | 42.9 |
|  | 10-19 | 2 | 9.5 |
|  | 20-29 | 8 | 38.1 |
|  | >=30 | 2 | 9.5 |
| Professional title | Senior | 7 | 33.3 |
|  | Associate senior | 14 | 66.7 |
|  | Intermediate | 0 | 0.0 |
| Education | Bachelor's degree | 3 | 14.3 |
|  | Master's degree | 7 | 33.3 |
|  | Doctoral degree | 11 | 52.4 |
| Professional field | Administrative management | 5 | 23.8 |
|  | Clinical nursing | 7 | 33.3 |
|  | Clinical medicine | 9 | 42.9 |
| Institution | Tertiary Grade A hospital | 19 | 90.5 |
|  | Higher education institution | 2 | 9.5 |

### 2.3 Expert response rate and revision suggestions

In round 1, 21 questionnaires were distributed and all 21 were returned, yielding a response rate of 100%. Eleven experts (52.3%) proposed revision suggestions. In round 2, all 21 questionnaires were again returned (100%), and two experts (9.52%) proposed additional revisions. Across the two rounds, 13 experts provided a total of 15 suggestions.

### 2.4 Expert authority

The reported authority coefficient was 0.836 in both rounds. This coefficient summarizes panelists’ self-reported judgment basis and familiarity and should not be interpreted as independent validation of the pathway. Response rates, revision participation, and authority coefficients are summarized in Table 2.

**Table 2.** Response rates, revision participation, and expert authority across Delphi rounds.

| **Round** | **Questionnaires distributed** | **Valid questionnaires returned** | **Response rate (%)** | **Experts with revision suggestions, n (%)** | **Ca** | **Cs** | **Cr** |
|---|---|---|---|---|---|---|---|
| Round 1 | 21 | 21 | 100.0 | 11 (52.4) | 0.942 | 0.729 | 0.836 |
| Round 2 | 21 | 21 | 100.0 | 2 (9.52) | 0.942 | 0.729 | 0.836 |

### 2.5 Concentration and coordination of expert opinions

Importance ratings and measures of dispersion are reported in Tables 3 and 4. Kendall’s W values are reported in Table 5 and describe concordance in relative rankings across indicators; statistical significance alone does not establish a high degree of agreement.

**Table 3.** Concentration of expert opinions for first-level indicators across two Delphi rounds.

| **First-level indicator** | **Round 1** |  |  | **Round 2** |  |  |
|  | **Importance (mean ± SD)** | **CV** | **Full-score rate (%)** | **Importance (mean ± SD)** | **CV** | **Full-score rate (%)** |
|---|---|---|---|---|---|---|
| Care access process | 4.67 ± 0.48 | 0.103 | 66.7 | 4.71 ± 0.46 | 0.098 | 71.4 |
| Diagnosis and treatment pathway | 4.95 ± 0.22 | 0.044 | 95.2 | 5.00 ± 0.00 | 0.000 | 100 |
| Knowledge guidance | 4.57 ± 0.50 | 0.109 | 52.3 | 4.61 ± 0.50 | 0.108 | 61.9 |
| Continuing care | 4.10 ± 1.06 | 0.151 | 57.1 | 4.71 ± 0.46 | 0.098 | 71.4 |
| Evaluation information | 4.19 ± 1.48 | 0.178 | 76.2 | 5.00 ± 0.00 | 0.000 | 100 |

**Table 4.**
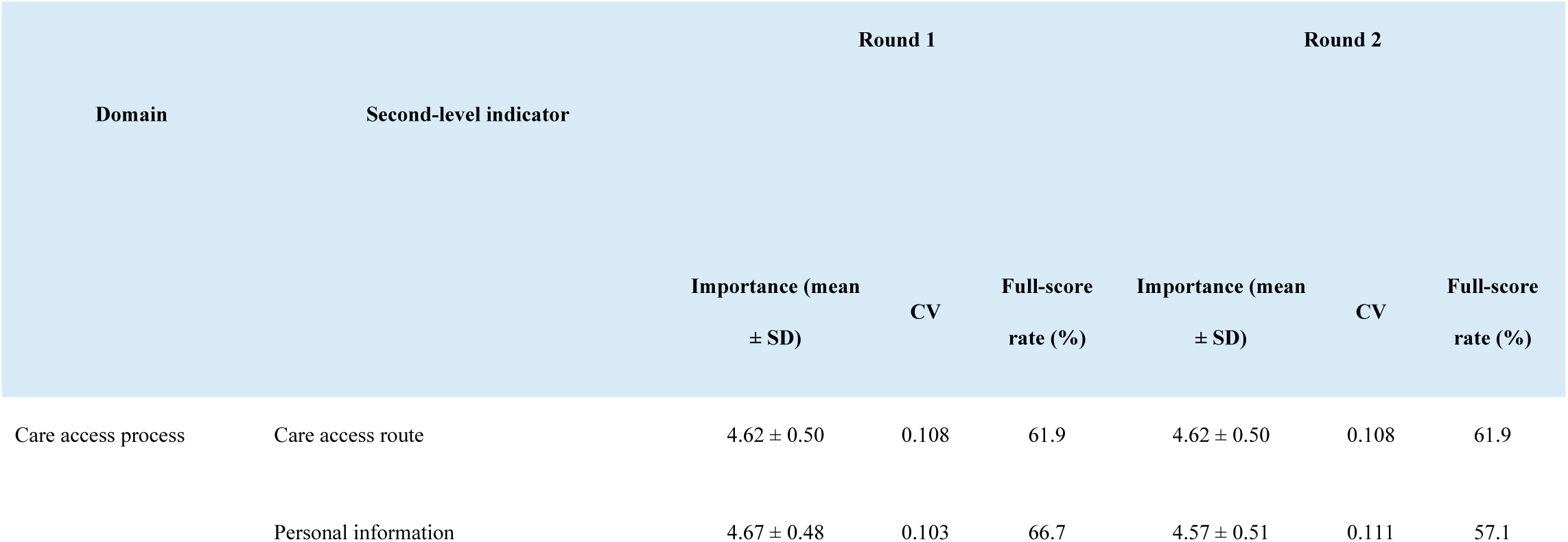
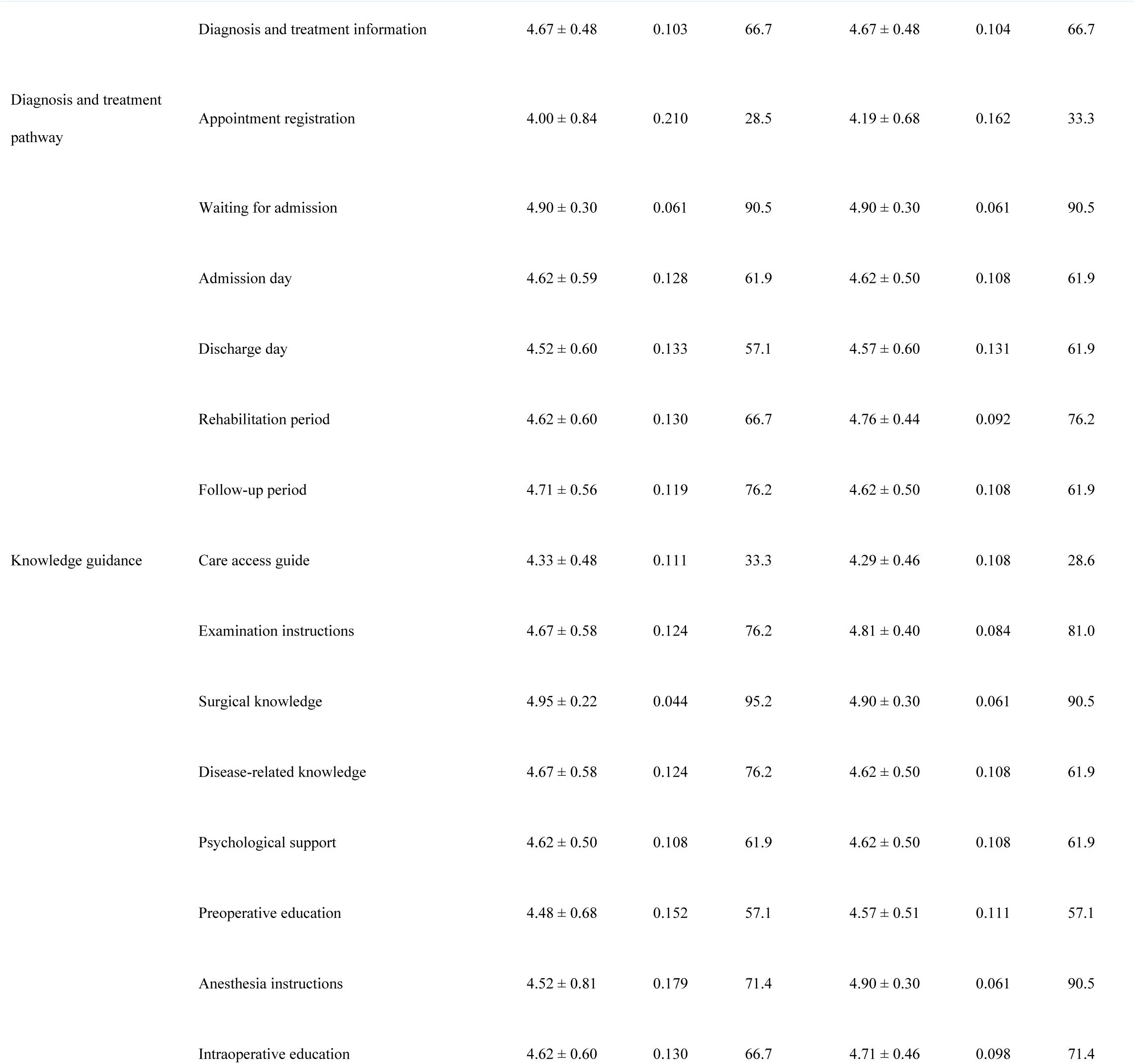
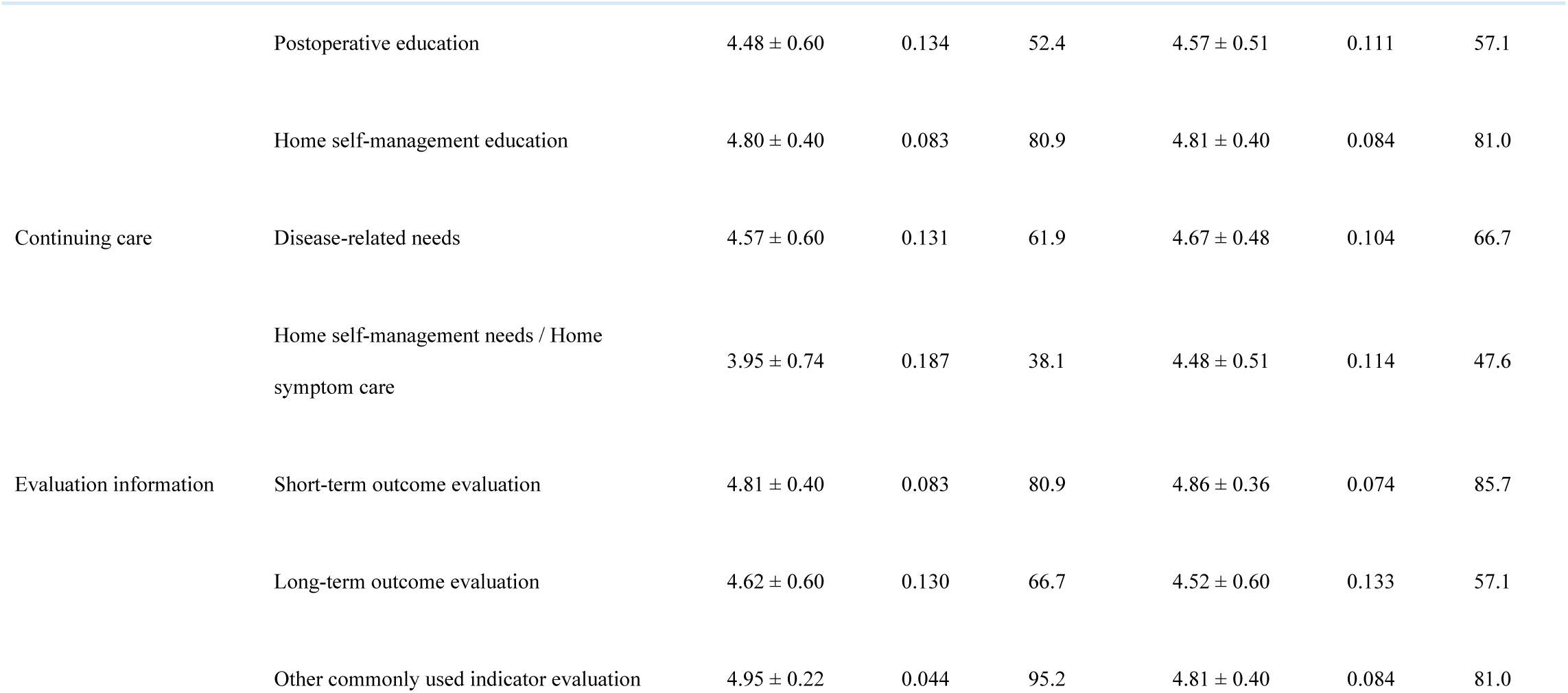
Concentration of expert opinions for second-level indicators across two Delphi rounds.

**Table 5.**
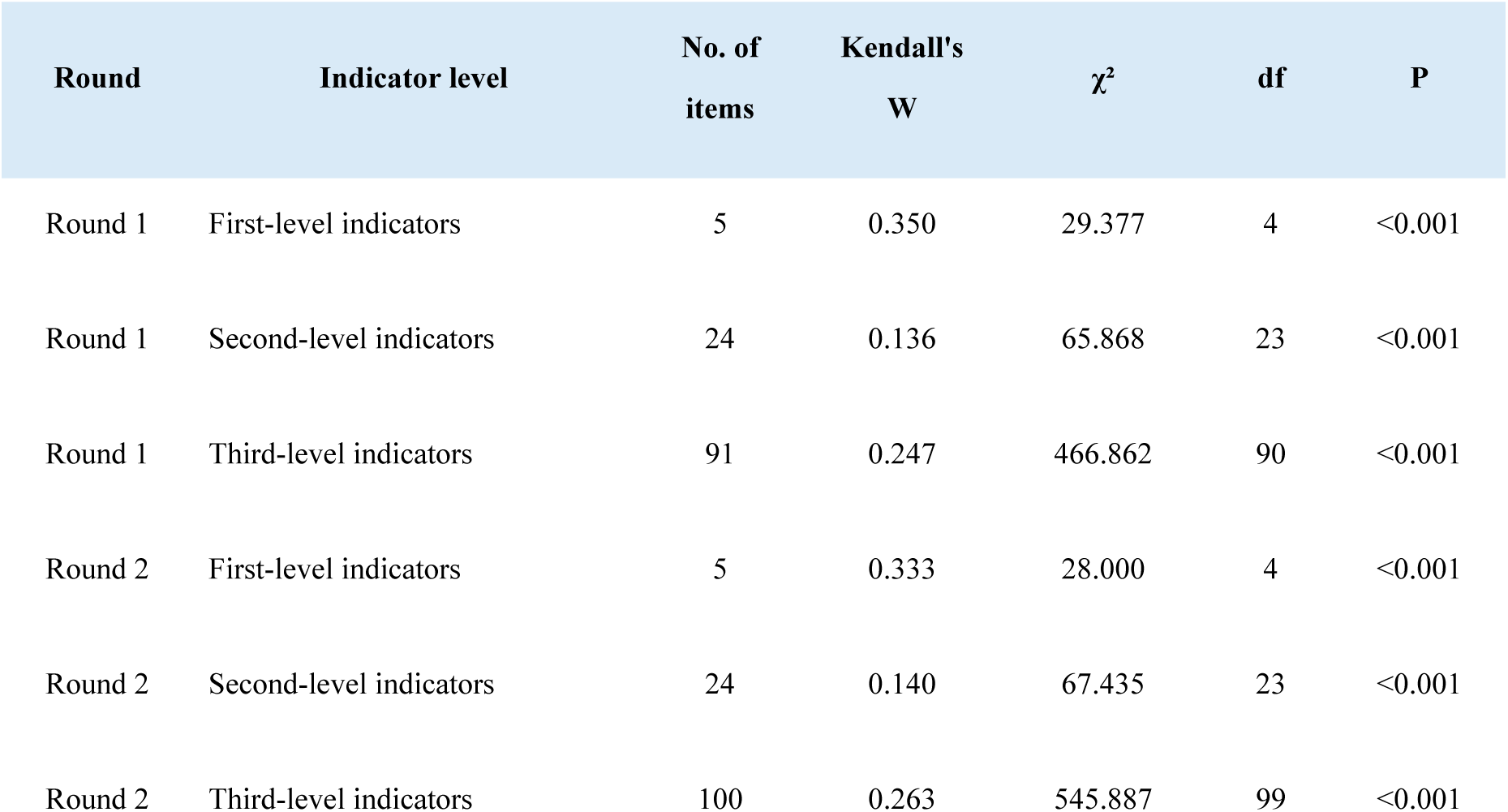
Kendall’s coefficients of concordance across Delphi rounds and indicator levels.

### 2.6 Results of the Delphi rounds

#### 2.6.1 Round-1 Delphi results

Based on third-level indicators, the mean importance score in round 1 was 4.746, and CV values ranged from 0.000 to 0.194 (mean CV 0.080). The main modifications made after round 1 are summarized in Table 6.

**Table 6.** Main modifications made between Delphi rounds based on expert feedback.

| **Round** | **Type of modification** | **Details** |
|---|---|---|
| Round 1 | Renamed second-level item | "Home self-management needs" was revised to "Home symptom care". |
| Round 1 | Deleted third-level item | "Current medical history" was deleted. |
| Round 1 | Renamed third-level item | "Wound care" (item 4.2.2) was revised to "Abnormal symptom care" because of overlap with item 3.10.1. |
| Round 1 | Reordered items | The positions of "Suture removal information reminder" and "Dressing change information reminder" were exchanged. |
| Round 1 | Added third-level items | "Psychiatric history", "Chief surgeon", "Item preparation (breast elastic bra)", "Prevention of adverse reactions", "Management of adverse reactions", and "Cultivation of self-management ability" were added. |
| Round 2 | Renamed third-level item | "Menstrual information" was revised to "Menstrual history". |
| Round 2 | Renamed third-level item | "Past medical history" was revised to "Other surgery-related contraindications". |
| Round 2 | Renamed third-level item | "Fasting and drinking restrictions" was revised to "Dietary preparation". |
| Round 2 | Renamed third-level item | "Self-preparation" was revised to "Self-condition preparation". |

#### 2.6.2 Round-2 Delphi results

In round 2, the mean importance score for third-level indicators was 4.791, and CV values ranged from 0.000 to 0.169 (mean CV 0.067). After incorporating the final revisions, the pathway comprised 5 first-level indicators, 24 second-level indicators, and 100 third-level indicators; the final framework is shown in Table 7.

**Table 7.** Final standardized day-surgery pathway for benign breast masses based on an Internet-based integrated medical-nursing care model.

| Indicator | Importance (mean ± SD) | CV | Full-score rate (%) |
|---|---|---|---|
| A Visit process | 4.71±0.46 | 0.098 | 71.4 |
| A1 Care access | 4.62±0.50 | 0.108 | 61.9 |
| A1.1 Online consultation via internet hospital | 4.86±0.36 | 0.074 | 85.7 |
| A1.2 In-person consultation at outpatient clinic | 4.76±0.44 | 0.092 | 76.2 |
| A2 Demographic information | 4.57±0.51 | 0.111 | 57.1 |
| A2.1 Name | 4.19±0.40 | 0.096 | 19.0 |
| A2.2 Date of birth | 4.76±0.44 | 0.092 | 76.2 |
| A2.3 Contact information | 4.95±0.22 | 0.044 | 95.2 |
| A2.4 Education level | 4.62±0.50 | 0.108 | 61.9 |
| A2.5 Marital status | 4.67±0.48 | 0.104 | 66.7 |
| A2.6 Economic status | 4.57±0.51 | 0.111 | 57.1 |
| A2.7 Occupation | 4.29±0.46 | 0.108 | 28.6 |
| A2.8 Medical insurance type | 5.00±0.00 | 0.000 | 100 |
| A3 Clinical information | 4.67±0.48 | 0.104 | 66.7 |
| A3.1 Attending physician | 4.62±0.59 | 0.128 | 66.7 |
| A3.2 Primary nurse | 4.95±0.22 | 0.044 | 95.2 |
| A3.3 Physical examination | 4.48±0.51 | 0.114 | 47.6 |
| A3.4 Mass location | 4.86±0.36 | 0.074 | 85.7 |
| A3.5 Mass characteristics | 4.52±0.51 | 0.113 | 52.4 |
| A3.6 Menstrual history | 4.76±0.44 | 0.092 | 76.2 |
| A3.7 History of blood transfusion | 4.95±0.22 | 0.044 | 95.2 |
| A3.8 Other surgery-related contraindications | 5.00±0.00 | 0.000 | 100 |
| A3.9 Psychiatric history | 4.62±0.50 | 0.108 | 61.9 |
| A3.10 Use of anticoagulants | 4.76±0.44 | 0.092 | 76.2 |
| A3.11 Operating surgeon | 4.67±0.48 | 0.104 | 66.7 |
| A3.12 Planned surgery date | 4.52±0.51 | 0.113 | 52.4 |
| B Diagnosis and treatment pathway | 5.00±0.00 | 0.000 | 100 |
| B1 Appointment registration | 4.19±0.68 | 0.162 | 33.3 |
| B1.1 Appointment registration flowchart | 4.52±0.51 | 0.113 | 52.4 |
| B1.2 Appointment rescheduling | 4.52±0.51 | 0.113 | 52.4 |
| B1.3 Appointment cancellation | 4.76±0.44 | 0.092 | 76.2 |
| B2 Waiting for admission | 4.90±0.30 | 0.061 | 90.5 |
| B2.1 Preoperative precautions | 4.95±0.22 | 0.044 | 95.2 |
| B2.2 Preoperative visit | 4.29±0.46 | 0.108 | 28.6 |
| B2.3 Preoperative readiness assessment (SAS and health-knowledge questionnaire) | 4.71±0.46 | 0.098 | 71.4 |
| B3 Admission day | 4.62±0.50 | 0.108 | 61.9 |
| B3.1 Admission instructions | 4.52±0.51 | 0.113 | 52.4 |
| B3.2 Examination precautions | 5.00±0.00 | 0.000 | 100 |
| B3.3 Anesthesia precautions | 5.00±0.00 | 0.000 | 100 |
| B3.4 Introduction to the surgical process | 4.33±0.48 | 0.111 | 33.3 |
| B4 Discharge day | 4.57±0.60 | 0.131 | 61.9 |
| B4.1 Discharge instructions | 4.71±0.46 | 0.098 | 71.4 |
| B4.2 Health guidance | 4.67±0.48 | 0.104 | 66.7 |
| B5 Rehabilitation period | 4.76±0.44 | 0.092 | 76.2 |
| B5.1 Precautions during rehabilitation | 4.52±0.51 | 0.113 | 52.4 |
| B5.2 Guidance on physical activity | 4.33±0.48 | 0.111 | 33.3 |
| B6 Follow-up period | 4.62±0.50 | 0.108 | 61.9 |
| B6.1 Follow-up reminder | 4.81±0.40 | 0.084 | 81.0 |
| B6.2 Community resource links | 4.52±0.51 | 0.113 | 52.4 |
| C Knowledge guidance | 4.61±0.50 | 0.103 | 61.9 |
| C1 Visit guide | 4.29±0.46 | 0.108 | 28.6 |
| C1.1 Registration guide | 4.67±0.48 | 0.103 | 66.7 |
| C1.2 Admission guide | 4.86±0.36 | 0.074 | 85.7 |
| C1.3 Discharge guide | 4.52±0.51 | 0.113 | 52.4 |
| C1.4 Medical insurance guide | 4.48±0.51 | 0.114 | 47.6 |
| C2 Examination guide | 4.81±0.40 | 0.084 | 81.0 |
| C2.1 Blood test instructions | 4.71±0.46 | 0.098 | 71.4 |
| C2.2 Breast ultrasound precautions | 4.57±0.51 | 0.111 | 57.1 |
| C2.3 X-ray precautions | 5.00±0.00 | 0.000 | 100 |
| C2.4 Electrocardiography precautions | 5.00±0.00 | 0.000 | 100 |
| C3 Surgical knowledge | 4.90±0.30 | 0.061 | 90.5 |
| C3.1 Core-needle biopsy for breast masses | 4.67±0.48 | 0.104 | 66.7 |
| C3.2 Excision of breast masses | 4.90±0.30 | 0.061 | 90.5 |
| C3.3 Vacuum-assisted minimally invasive resection of breast masses | 4.95±0.22 | 0.044 | 95.2 |
| C4 Disease knowledge | 4.62±0.50 | 0.108 | 61.9 |
| C4.1 Breast disease knowledge | 4.90±0.30 | 0.061 | 90.5 |
| C4.2 Clinical manifestations | 4.81±0.40 | 0.084 | 81.0 |
| C4.3 High-risk factors for disease occurrence | 4.95±0.22 | 0.044 | 95.2 |
| C4.4 Common screening and diagnostic methods | 4.81±0.40 | 0.084 | 81.0 |
| C4.5 Choice of treatment modality | 4.86±0.36 | 0.074 | 85.7 |
| C5 Psychological support | 4.62±0.50 | 0.108 | 61.9 |
| C5.1 Psychological assessment (SAS and health-knowledge questionnaire) | 5.00±0.00 | 0.000 | 100 |
| C5.2 Psychological counselling | 5.00±0.00 | 0.000 | 100 |
| C6 Preoperative education | 4.57±0.51 | 0.111 | 57.1 |
| C6.1 Orientation to the environment | 4.86±0.36 | 0.074 | 85.7 |
| C6.2 Dietary preparation | 4.81±0.40 | 0.084 | 81.0 |
| C6.3 Preparation of required items | 4.86±0.36 | 0.074 | 85.7 |
| C6.4 Personal preparation | 4.76±0.54 | 0.113 | 81.0 |
| C7 Anesthesia education | 4.90±0.30 | 0.061 | 90.5 |
| C7.1 Introduction to anesthesia methods | 4.90±0.30 | 0.061 | 90.5 |
| C7.2 Prevention of adverse reactions | 5.00±0.00 | 0.000 | 100 |
| C7.3 Management of adverse reactions | 5.00±0.00 | 0.000 | 100 |
| C8 Intraoperative education | 4.71±0.46 | 0.098 | 71.4 |
| C8.1 Introduction to the main operative steps | 4.95±0.22 | 0.044 | 95.2 |
| C8.2 Estimated operative time | 5.00±0.00 | 0.000 | 100 |
| C8.3 Guidance on emotional regulation | 4.95±0.22 | 0.044 | 95.2 |
| C9 Postoperative education | 4.57±0.51 | 0.111 | 57.1 |
| C9.1 Observation in the recovery room | 4.90±0.30 | 0.061 | 90.5 |
| C9.2 Guidance on postoperative pain management | 4.95±0.22 | 0.044 | 95.2 |
| C9.3 Guidance on postoperative wound care | 4.95±0.22 | 0.044 | 95.2 |
| C10 Home self-management education | 4.81±0.40 | 0.084 | 81.0 |
| C10.1 Wound care | 4.95±0.22 | 0.044 | 95.2 |
| C10.2 Dietary education | 5.00±0.00 | 0.000 | 100 |
| C10.3 Self-examination method | 5.00±0.00 | 0.000 | 100 |
| C10.4 Exercise education | 4.90±0.30 | 0.061 | 90.5 |
| C10.5 Prevention and treatment education | 5.00±0.00 | 0.000 | 100 |
| C10.6 Cultivation of self-management ability | 4.95±0.22 | 0.044 | 95.2 |
| D Continuing care | 4.71±0.46 | 0.098 | 71.4 |
| D1 Disease-related needs | 4.67±0.48 | 0.104 | 66.7 |
| D1.1 Pathology report reminder | 4.76±0.44 | 0.092 | 76.2 |
| D1.2 Dressing-change reminder | 4.52±0.51 | 0.113 | 52.4 |
| D1.3 Suture-removal reminder | 4.43±0.75 | 0.169 | 57.1 |
| D1.4 Regular follow-up reminder | 5.00±0.00 | 0.000 | 100 |
| D2 Home symptom care | 4.48±0.51 | 0.114 | 47.6 |
| D2.1 Observation of abnormal symptoms | 5.00±0.00 | 0.000 | 100 |
| D2.2 Care for abnormal symptoms | 4.90±0.30 | 0.061 | 90.5 |
| D2.3 Gradual resumption of activity | 4.90±0.30 | 0.061 | 90.5 |
| D2.4 Use of health resources | 4.90±0.30 | 0.061 | 90.5 |
| E Evaluation information | 5.00±0.00 | 0.000 | 100 |
| E1 Short-term outcome evaluation | 4.86±0.36 | 0.074 | 85.7 |
| E1.1 Pain score | 5.00±0.00 | 0.000 | 100 |
| E1.2 Anxiety score | 4.90±0.30 | 0.061 | 90.5 |
| E1.3 Wound-healing rate | 5.00±0.00 | 0.000 | 100 |
| E1.4 Local bleeding rate | 5.00±0.00 | 0.000 | 100 |
| E1.5 Local infection rate | 5.00±0.00 | 0.000 | 100 |
| E2 Long-term outcome evaluation | 4.52±0.60 | 0.133 | 57.1 |
| E2.1 Scar repair status | 5.00±0.00 | 0.000 | 100 |
| E2.2 Degree of limitation in range of motion on the affected side | 5.00±0.00 | 0.000 | 100 |
| E2.3 Postoperative hematoma rate | 4.95±0.22 | 0.044 | 95.2 |
| E2.4 Unplanned reoperation rate | 5.00±0.00 | 0.000 | 100 |
| E3 Other commonly used evaluation indicators | 4.81±0.40 | 0.084 | 81.0 |
| E3.1 Online consultation rate | 4.90±0.30 | 0.061 | 90.5 |
| E3.2 Care efficiency | 4.71±0.56 | 0.119 | 76.2 |
| E3.3 Patient satisfaction | 4.81±0.51 | 0.106 | 85.7 |
| E3.4 Trust in the hospital | 4.76±0.54 | 0.113 | 81.0 |
| E3.5 Adverse event rate | 4.52±0.51 | 0.113 | 52.4 |
| E3.6 Readmission rate | 4.76±0.44 | 0.092 | 76.2 |
| E3.7 Medical resource utilization | 4.71±0.46 | 0.098 | 71.4 |
| E3.8 Evaluation of day-surgery pathway optimization | 4.81±0.40 | 0.084 | 81.0 |

#### 2.6.3 Final pathway framework and patient journey map

Following Delphi consultation, the final pathway framework consisted of five first-level indicators, 24 second-level indicators, and 100 third-level indicators. To further demonstrate how these indicators could be translated into clinical practice, a patient journey map was developed to illustrate the timing, responsible roles, digital support functions, decision points, and escalation procedures across the perioperative trajectory (Table 8).

**Table 8.** Patient journey map of the internet-enabled physician–nurse collaborative pathway for benign breast-mass day surgery.

| Time point | Patient needs / clinical stage | Nursing responsibilities | Physician responsibilities | Internet platform functions | Decision points and escalation rules |
|---|---|---|---|---|---|
| After surgical scheduling (approximately 3 days before surgery) | Patients require information regarding surgery process, examination preparation, anesthesia, and expected recovery | • Complete platform onboarding<br>• Assess baseline anxiety and knowledge<br>• Provide standardized education materials<br>• Identify information gaps and psychological concerns | • Confirm surgical plan when clinical questions arise<br>• Provide clarification regarding diagnosis and treatment decisions | • Provide personalized education modules<br>• Deliver reminders and pathway instructions<br>• Enable online consultation | Decision point: Is the patient adequately prepared?<br>• Routine questions → nurse follow-up<br>• Medical concerns or contraindications → physician review |
| One day before surgery | Patients need confirmation of preparation requirements and reduction of uncertainty | • Verify fasting requirements, personal preparation, required documents, and postoperative supplies<br>• Confirm completion of essential education<br>• Contact patients who have not accessed key information | • Address procedure-related concerns requiring medical judgment | • Automated reminders<br>• Preparation checklist completion | Escalation criteria:<br>• Severe anxiety<br>• New symptoms<br>• Medication-related concerns<br>→ physician or surgical team assessment |
| Day of surgery | Patients require coordinated admission, procedure preparation, and emotional support | • Complete preparation checklist<br>• Provide emotional support<br>• Reinforce perioperative instructions<br>• Assess patient readiness | • Confirm procedure plan<br>• Explain surgical issues and answer medical questions<br>• Provide clinical decision-making | • Navigation information<br>• Digital checklist support | Decision point: Patient suitable to proceed?<br>• Routine preparation completed → proceed<br>• Abnormal findings → clinical reassessment |
| Immediately after surgery and discharge | Patients need guidance on wound care, pain control, activity restrictions, and warning symptoms | • Provide discharge education<br>• Assess pain and wound-related concerns<br>• Explain symptom monitoring and self-management | • Evaluate suspected complications<br>• Provide medical advice when escalation is required | • Postoperative education<br>• Symptom reporting channel<br>• Wound photo submission | Escalation rules:<br>• Mild expected symptoms → nurse guidance<br>• Suspected bleeding, infection, or abnormal findings → physician review or hospital visit |
| Postoperative days 1–7 | Patients require recovery support, pathology information, and reassurance | • Monitor recovery progress<br>• Provide rehabilitation guidance<br>• Reinforce self-management<br>• Conduct satisfaction assessment | • Interpret pathology-related issues<br>• Manage abnormal recovery conditions | • Pathology reminders<br>• Follow-up communication<br>• Online consultation | Decision point: Is recovery within expected range?<br>• Normal recovery → routine follow-up<br>• Abnormal symptoms → escalation and clinical evaluation |

## 3. Discussion

### 3.1 Principal findings

This study developed and evaluated an internet-enabled physician–nurse collaborative pathway for patients undergoing day surgery for benign breast masses. The pathway was developed through a structured process integrating literature review, patient survey findings, stakeholder interviews, and Delphi consultation. The final framework consisted of five first-level indicators, 24 second-level indicators, and 100 third-level indicators, reflecting key components of medical–nursing collaborative care, including access coordination, diagnostic and treatment information, knowledge guidance, continuing care, and outcome evaluation.

### 3.2 How the pathway may improve perioperative support

The potential contribution of this pathway is not simply the introduction of an internet platform, but the integration of digital communication with predefined physician and nursing responsibilities across perioperative transitions. Previous digital interventions have demonstrated benefits for selected outcomes, but digital tools alone may not resolve fragmented information delivery or unclear responsibility allocation[7,9,12,15,19]. In this pathway, the internet platform functions as a coordination infrastructure, while nurses and physicians remain responsible for clinical assessment, decision-making, and escalation.

The proposed workflow can be operationalized through predefined time points and responsibilities:The patient journey map (Table 8) further clarifies how the pathway can be operationalized in clinical practice by linking each perioperative stage with responsible professionals, digital functions, and escalation procedures. This structure may facilitate consistent implementation across care transitions and provide measurable targets for future implementation evaluation.

Before surgery (approximately 3 days before the procedure), nurses initiate platform onboarding, confirm patient access, provide standardized education regarding the surgical process, anesthesia, preparation requirements, and expected recovery, and assess baseline anxiety and knowledge. Patients who fail to access essential information within the specified period receive nurse reminders or telephone support.

One day before surgery, nurses perform preparation verification, including fasting requirements, personal preparation, required documents, and postoperative supplies. If patients demonstrate insufficient understanding or report significant anxiety, nurses provide additional education or psychological support. Concerns involving medical decisions, abnormal symptoms, or contraindications are escalated to physicians.

On the procedure day, nurses complete a structured preparation checklist and reassess patient understanding and emotional status. Physicians confirm surgical plans, explain procedure-related issues, and address questions requiring clinical judgment. This division allows nurses to focus on coordination, education, and monitoring, while physicians retain responsibility for diagnosis-related and treatment-related decisions.

After discharge, nurses provide scheduled follow-up support regarding wound care, pain management, activity restrictions, and recovery expectations. Patients can report symptoms through the platform, including wound concerns or other postoperative problems. A predefined escalation pathway is applied: routine questions are managed by nurses; symptoms suggesting possible complications, unclear pathology-related issues, or treatment decisions are reviewed by physicians; urgent symptoms trigger recommendation for in-person assessment or emergency care.

This structured approach may reduce uncertainty by ensuring that patients receive consistent information and know when and how to seek professional assistance. Importantly, the pathway represents a coordinated care model rather than a digital-only intervention.

### 3.3 Relationship between knowledge improvement and anxiety reduction

The preliminary survey identified seven factors associated with preoperative anxiety, including knowledge related to the day-surgery process, anesthesia, preoperative preparation, pain management, and wound care. These findings were used to prioritize education-related pathway components. Because these data were cross-sectional, they identify potential education targets rather than establish that insufficient knowledge causes anxiety[16].The findings may help identify candidate topics for patient education, but whether education addressing these topics reduces anxiety requires intervention-based evaluation. Evidence from breast cancer surgery provides relevant, although mixed, context: an informative mobile application reduced early postoperative anxiety and distress [7], whereas a trial of additional preoperative video information improved patients’ ability to identify treatment options without significantly reducing perioperative anxiety [17]. Differences in patient populations, intervention content, and outcome measures and timing warrant caution when applying these findings to patients undergoing day surgery for benign breast masses [18].

### 3.4 Interpretation of the framework development

The framework drew on several information sources and was refined through expert importance ratings. These sources may support the relevance of proposed content, but their contributions must be traceable to the item-development process. High response rates indicate sustained panel participation, and importance ratings describe expert judgments; neither establishes implementation feasibility, patient acceptability, or clinical effectiveness. These outcomes require separate empirical evaluation.

### 3.5 Practical implications of the pathway

The final pathway covers care access, diagnosis and treatment pathway, knowledge guidance, continuing care, and evaluation information, thereby linking online and offline care across the entire perioperative journey. Items such as planned surgery date information, pathology report reminders, dressing-change and suture-removal reminders, abnormal symptom care, community resource links, and self-management training were intended to address needs identified in the preliminary phase. The inclusion of psychological assessment and counselling, as well as outcome indicators such as anxiety score, patient satisfaction, readmission, and medical-resource utilization, identifies potential domains for subsequent evaluation.

### 3.6 Limitationsand future directions

This development study has limitations. Patient needs were elicited at a single hospital, and the interviews focused on patients with moderate-to-high preoperative anxiety. The professional panel may not represent all settings or end users. Ratings assessed perceived importance rather than implementation feasibility or patient acceptability. The framework has not been tested for workload, usability, cost, or clinical outcomes. Its transferability and operational performance therefore require further evaluation.

The proposed rationale for physician–nurse collaboration is to connect complementary responsibilities across perioperative transitions. Nurses would coordinate education, assess patients’ understanding and reported concerns, and identify issues requiring clinical review. Physicians would address questions involving diagnosis, treatment decisions, interpretation of pathology findings, and suspected complications. Internet-enabled functions could support this coordination by making relevant information available across encounters and recording the status of follow-up tasks. For example, a patient’s postoperative concern could initiate nursing assessment, referral for physician review when indicated, and subsequent confirmation that the management plan has been communicated and understood. This mechanism requires explicit task ownership, escalation criteria, response arrangements, and documentation requirements. These operational details should be specified and evaluated before the framework is implemented in routine practice.

## 4. Conclusion

This study developed a proposed day-surgery pathway framework for benign breast masses incorporating internet-enabled physician–nurse collaboration. The framework drew on literature, patient survey findings, stakeholder interviews, and expert importance ratings. It provides a candidate structure for subsequent operational development and evaluation; its feasibility, acceptability, and effects on care continuity and clinical outcomes remain to be established.

## 5. Declarations

### 1) List of abbreviations

Ca: Judgment basis of experts

Cr: Expert authority coefficient

CV: Coefficient of variation

IQR: Interquartile range

SAS: Self-Rating Anxiety Scale

SPSS: Statistical Package for the Social Sciences

W: Kendall’s coefficient of concordance

χ²: Chi-square

df: Degrees of freedom

P: P-value

IAAS: International Association of Ambulatory Surgery

mHealth: Mobile health

eHealth: Electronic health

### 2) Ethics approval and consent to participate

This study was performed in accordance with the ethical principles of the Declaration of Helsinki. This study was approved by the Medical Ethics Committee of Hunan Provincial People’s Hospital (Approval No. 2024-96.1). Written informed consent was obtained from all individual participants included in the study prior to data collection. All patient data were anonymized and analyzed confidentially to protect personal privacy.

### 3) Consent for publication

All participants signed written informed consent before data collection. All patient data were anonymized to protect privacy. All authors approve manuscript publication. No competing interests exist.

### 4) Availability of data and materials

The raw survey, interview and Delphi expert consultation datasets generated and analysed during this study are not publicly available to protect the privacy of participants and expert confidentiality. De-identified aggregated analytical data supporting the findings of this paper can be obtained from the corresponding author upon reasonable written request with a formal data access agreement.

### 7) Authors’ contributions

Shanshan Lei and Hui Li made substantial contributions to the conception, drafting and design as well as acquisition of funding. Yingyao Xiao, Liyan Jiang and Dong Jiang participated in data collection and Fang Xiong performed the statistical analysis. Yingyao Xiao contributed to manuscript drafting, revision and approval and Shanshan Lei supervised the research group.

All authors read and approved the final manuscript.

## Acknowledgements

The authors thank all participating experts and patients, as well as the staff of Hunan Provincial People’s Hospital, for their support in this study.

